# Use of ICD-10 Z-Codes for Social Determinants of Health in English Hospital Inpatient Data

**DOI:** 10.64898/2026.12.06.26369493

**Authors:** Jialan Hong, Madison Murphy, Ellie Day, Frank de Vocht, Isobel Thompson-Ward

## Abstract

**Background:** Social determinants of health (SDOH) drive health outcomes and healthcare use. International Classification of Disease codes (10^th^ edition, ICD-10) enable structured recording of social circumstances (Z55-Z65, Z-codes), but evidence on their utilisation outside the United States is limited. This study examined national trends, variation, and factors associated with SDOH Z-code documentation in English hospital inpatient care.

**Methods:** We conducted a retrospective study using Hospital Episode Statistics Admitted Patient Care data for patients aged ≥16 years. Z-codes were identified in any diagnostic position. Annual aggregated episodes (2014/15-2023/24) described recording by social domain and provider. Weighted multilevel logistic regression examined associations with patient and provider characteristics, admission and discharge characteristics, and primary diagnosis in 2023/24. Alignment with deprivation and proxy indicators of social need was also assessed.

**Results:** Z-code recording increased from 0.70% of episodes in 2014/15 to 0.97% in 2023/24 and varied across providers. Recording was concentrated in social and family circumstances codes (60% in 2023/24). In 2023/24, adjusted odds were higher for patients from the most deprived areas (OR=1.80, 95%CI=1.71-1.90), emergency (OR=2.46, 95%CI=2.26-2.68) or maternity admissions (OR=2.47, 95%CI=1.93-3.17), hospital stays ≥3 days (OR=2.21, 95%CI=2.07-2.35), and mental health diagnoses (OR=4.81, 95%CI=4.16-5.56). Recording did not consistently increase across deprivation deciles.

**Conclusion:** SDOH Z-codes remain infrequently and inconsistently recorded in English inpatient data, providing a selective picture of patients’ social circumstances. Clearer recording requirements and integration into clinical workflows, linked to responses to identified needs, could support tailored care, discharge planning and referrals for social support, while improving evidence for research and service planning.

**Highlights:**

- SDOH Z-codes were recorded in fewer than 1% of English inpatient episodes.
- Recording was concentrated in a few social domains and clinical settings.
- Recording varied across regions and healthcare providers.
- Selective recording limits assessment of the extent and distribution of determinants of health.
- Better recording, linked to action, could support tailored care and safer discharge.

**Key Summary:**

- **What is already known on this topic** - *Social determinants of health (SDOH) can substantially influence health outcomes, and ICD-10 Z-codes (Z55-Z65) were introduced to enable structured documentation of social need in healthcare data. International evidence suggests increasing but inconsistent use; recording in English hospital data remains poorly understand*.
- **What this study adds** - *This national study shows that SDOH Z-codes are rarely used in English inpatient care (<1% of episodes), are concentrated in a small number of domains and clinical settings and align poorly with deprivation and proxy indicators of social need. Current Z-code documentation reflects selective recording rather than systematic identification of social circumstances*.
- **How this study might affect research, practice or policy -** *More consistent recording, linked to appropriate responses, could help teams tailor care, coordinate referrals for social support and plan safer discharge. It could also inform service planning and evaluation of inequalities. Clearer guidance and integration into clinical workflows are needed; current recording is insufficient to reliably identify the extent and distribution of social need*.

## 1. Introduction

Social determinants of health (SDOH) are non-medical factors that capture the conditions in which people are born, grow, work, live, and age, as well as the broader forces and systems shaping these conditions (World Health Organization). These determinants create a social gradient in health: people living in more deprived areas have shorter life expectancy and spend more years with disability than those who are wealthier (Marmot, 2020). Importantly, these inequalities are not inevitable and can be reduced through collective action (Whitehead, 1991).

Identifying socioeconomic factors is critical to understanding the upstream drivers of illness, informing resource allocation, and developing policies to reduce health inequalities. Systematically collecting, analysing, and reporting data on SDOH enables health systems to identify populations experiencing social and economic adversity, design more equitable and person-centred services and policies, and monitor inequalities over time (World Health Organization, 2024). It also facilitates research on the impact of social context on health, and enhances integration between healthcare, public health, and social care. However, routine capture of patient-level SDOH remains limited, partly because health systems have traditionally relied on area-level deprivation measures rather than individual-level recording (Moscrop et al., 2020, Heidari et al., 2022).

One approach is to record information relating to social circumstances directly within Electronic Health Record (EHRs) using the existing clinical coding framework. The International Classification of Diseases, 10th Revision (ICD-10), includes Z-codes (Z55-Z65) that provide a standardised mechanism to document social, economic, and environmental factors such as housing instability, financial hardship, and occupational hazards (World Health Organization, 2016). These codes are embedded in most EHR systems and are encouraged for use in some countries, for example, by the American Hospital Association (American Hospital Association, 2022). International studies report increasing use of these codes, but uptake remains low overall (median 1.2%, range 0.4%-17.6%) and concentrated in housing, economic and family circumstances, and more common among socioeconomically disadvantaged patients and those with mental health conditions (Fernandes et al., 2025, Baker et al., 2025, Aswani et al., 2025). In England, ICD-10 is routinely used to code hospital diagnoses. However, national clinical coding standards restrict the use of SDOH Z-codes (Z55-Z65) to circumstances that influence the patient’s current condition and provide relevant clinical information, subject to specified exceptions (NHS England, 2026). Consequently, social circumstances documented in clinical notes are not necessarily coded. A previous study in a single NHS mental health trust found that social determinants were rarely coded (Kinderman et al., 2023), and their use across hospital inpatient care has not been previously assessed.

This study examines SDOH Z-code use in Hospital Episode Statistics data for England from 2014/15 to 2023/24. Objectives were: 1) to examine changes in Z-code use over the past 10 years; 2) to identify patient, clinical, and provider characteristics associated with Z-code documentation; and 3) to assess concordance between Z-code documentation and or proxy measures of social need.

## 2. Method

### 2.1. Study design and data source

This retrospective study used Hospital Episode Statistics Admitted Patient Care (HES APC), an administrative dataset covering all admissions to National Health Service (NHS) hospitals and NHS-funded independent providers in England (NHS Digital). Each anonymised record contains demographic information (age, sex, ethnicity, area of residence, Index of Multiple Deprivation [IMD]), administrative details (admission and discharge dates, admission method, discharge destination, etc) and clinical information (ICD-10 diagnoses).

### 2.2. Inclusion and exclusion criteria

We included finished consultant episodes (FCEs) for patients aged 16 years and older between April 2014 and March 2024 (financial years in the NHS in England). Each FCE required a valid ICD-10 primary diagnosis code. We excluded episodes with missing or invalid provider codes, primary diagnoses, admission or discharge dates, or IMD information (for the 2023/24 cohort). Duplicate and incomplete records were also excluded.

### 2.3. Analytical cohorts

Two cohorts were defined (Figure 1). Cohort 1 comprised annual aggregate counts of eligible episodes from 2014/15 to 2023/24 (total FCEs: 159,718,023) to assess temporal trends. Cohort 2 focused on 2023/24 (total FCEs: 17,210,378) and included: (i) all episodes with at least one SDOH Z-code (Z55-Z65; n=167,341); and (ii) a 10% random sample of episodes without SDOH Z-codes (n=1,703,549). This design maximised statistical power for the regression analysis while maintaining computational feasibility.

**Figure 1:**
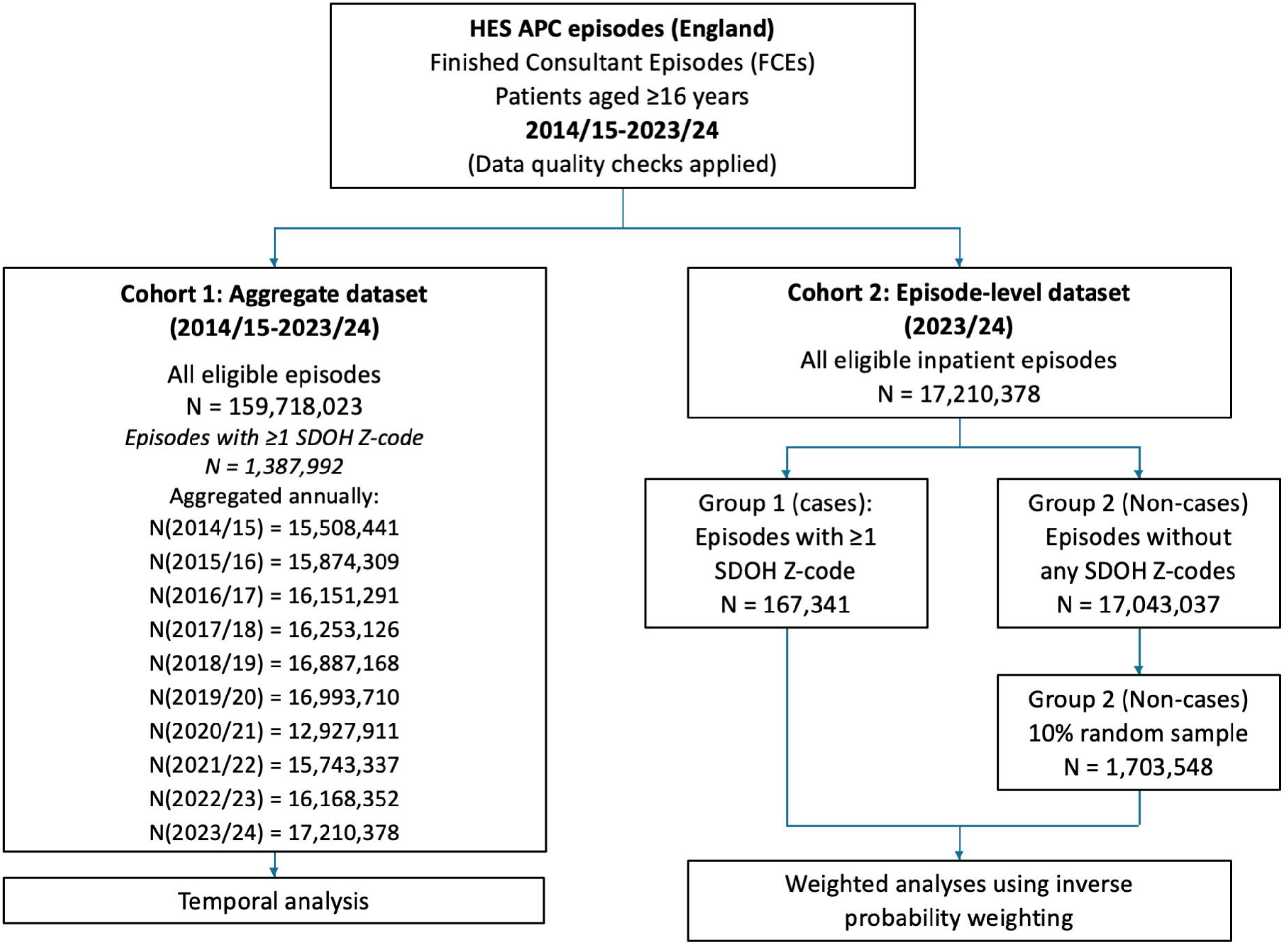
Flow chart of data selection process. Note: Eligible episodes were finished consultant episodes for patients aged ≥16 years that met the study’s inclusion and data-quality criteria. An episode was classified as containing an SDOH Z-code if at least one SDoH Z-code was recorded in any diagnostic position.

### 2.4. Study measures

#### 2.4.1. Outcome

The primary outcome was the documentation of at least one SDOH Z-code in any diagnostic field (binary) during an episode. Z-codes will be grouped into six domains following prior literature (Bensken et al., 2022, Fernandes et al., 2025): education and literacy (Z55), employment and occupational factors (Z56-Z57), physical environment (Z58), housing and economic circumstances (Z59), social and family context (Z60-Z63), and psychosocial and behavioural challenges (Z64-Z65). At the provider level, we grouped eligible NHS-funded episodes by provider identifier and financial year, including NHS trusts and independent-sector providers. We derived a binary indicator for each provider-year, coded as 1 if at least one episode contained a prespecified SDOH Z-code and 0 otherwise. Only providers contributing eligible episodes that year were included. This was captured as a binary variable per provider-year. This measure describes whether SDOH Z-code recording occurred within a provider in a given year, without distinguishing between organisational coding practices, individual clinical documentation, or other factors influencing recording.

#### 2.4.2. Covariates

Demographic characteristics included age, sex, ethnicity, IMD deprivation decile, and rural-urban residence. Clinical characteristics included primary diagnostic category (mental health, maternal/perinatal, injury/poisoning, or general physical health), admission method (elective, emergency, maternity, or transfer), and length of hospital stay (0, 1-2, or 3+ days), admission source (place of residence, other provider or institution), and discharge destination (place of residence, other provider or institution, or patient died), provider-level characteristics included provider type (NHS or independent) and geographic region. Full definitions are in Appendix Table S1.

#### 2.4.3. Missingness

Missing values for ethnicity, deprivation, rural-urban status, and region were supplemented using previously recorded information linked through patient identifiers, where available. Any remaining missing values were reported as a separate category in descriptive analyses. Regression models used complete-case analysis, excluding records with missing values in any model covariates.

### 2.5. Statistical analysis

#### 2.5.1. Temporal trends in Z-code utilisation (Cohort 2014/15-2023/24)

Descriptive time series analysis was used to examine annual trends in SDOH Z-code documentation rates in hospital episodes across England from 2014/15 to 2023/24, expressed as proportions and stratified by provider type and Z-code domain. We also examined the proportion of providers recording at least one Z-code per year, overall to look at national variability as well as stratified by provider type. Providers were ranked according to their ten-year median Z-code rate and visualised using caterpillar plots, with the 25th and 75th percentiles displayed to illustrate variability.

#### 2.5.2. Descriptive analysis of Z-code usage (Cohort 2023/24)

For the 2023/24 cohort, the prevalence of SDOH Z-codes was summarised across demographic, clinical, and provider-level characteristics using probability-weighted estimates, with SDOH Z-code episodes weighted 1 (sampled with certainty) and non-SDOH episodes weighted 10 (reflecting the 1-in-10 sampling fraction), ensuring all estimates are representative of the full FCE population. An alluvial diagram was used to visualise the association between each patient’s primary diagnosis, grouped by ICD-10 chapter, to the first SDOH Z-codes documented within the same hospital episode. Regional variation in SDOH Z-code recording among NHS providers in 2023/24 was mapped using two measures: the proportion of all eligible NHS-funded hospital episodes in each region containing at least one SDOH Z-code, and the proportion of all NHS provider sites contributing eligible episodes in each region that recorded at least one such code.

#### 2.5.3. Episode characteristics associated with Z-code use (2023/24)

Univariate and multilevel logistic regression was used to identify factors associated with the presence of any SDOH Z-code at the episode. Multilevel logistic regression models included demographic, clinical, and provider-level covariates, with episodes nested in patients, nested in providers. Sampling weights were applied to account for the oversampling of Z-coded episodes, and adjusted odds ratios with 95% confidence intervals were reported.

#### 2.5.4. Concordance with external and proxy SDOH measures (2023/24)

Concordance between Z-code use and proxy SDOH were assessed by examining variation in Z-code prevalence across IMD deciles and calculating the Slope Index of Inequality (SII) and Relative Index of Inequality (RII). Concordance analyses evaluated the alignment between deprivation and Z55-Z59 codes (education, employment, and economic domains), as well as between mental and behavioural disorders (identified by ICD-10 F00-F99) and Z64-Z65 codes (psychosocial or behavioural problems). Agreement was quantified using standardised percentage differences, correlation measures, and kappa statistics.

#### 2.5.5. Missing data and statistical software

All analyses used complete cases. Stata 19 was used for data preparation and analysis and R 5.4 for visualisation.

## 3. Results

### 3.1. Trends in Z-code use (2014/15-2023/24)

The proportion of inpatient episodes with at least one SDOH Z-code rose from 0.70% in 2014/15 to 0.97% in 2023/24, peaking at 1.06% in 2022/23 (Figure 2a). Independent providers had lower rates for most years but showed a sharp temporary increase to 3.66% in 2022/23 before declining again. The proportion of providers recording any Z-code fluctuated slightly over time, with NHS-funded providers consistently showing higher uptake than independent providers (92.2% vs 44.7% in 2023/24; Figure 2b). Across the decade, social and family circumstances (Z60-Z63) was the most commonly recorded domain, followed by housing and economic circumstances (Z59). Education and literacy (Z55) were rarely recorded (Figure S1).

**Figure 2:**
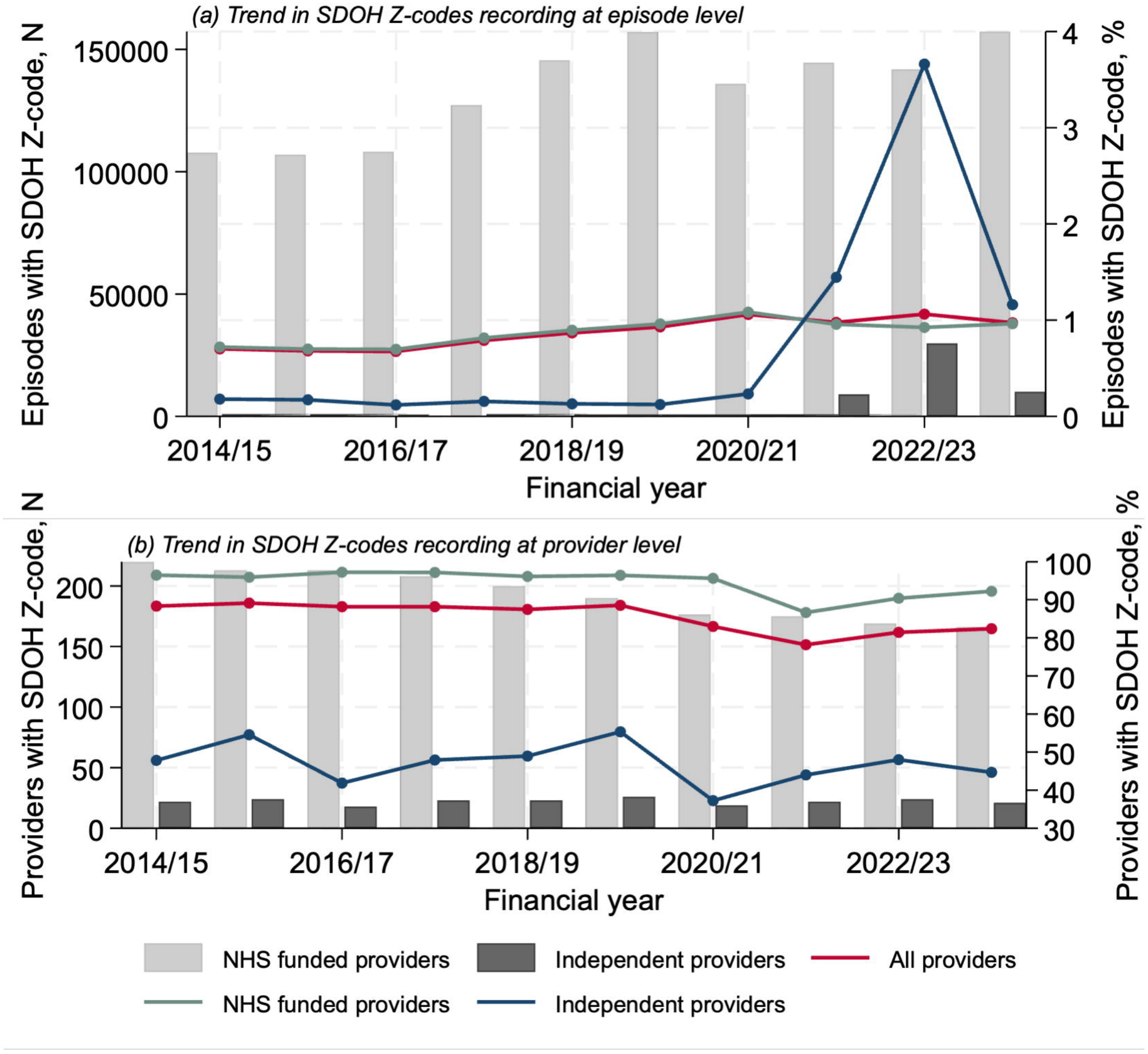
Temporal trends in SDOH Z-code usage at episode and provider levels, 2014/15-2023/24. Note: Grey bars show the number of episodes/providers with at least one SDOH Z-code recorded in a given year (left y-axis), stratified by provider site type (NHS-funded providers in light grey; independent providers in dark grey). Lines show the percentage of episodes/providers recording ≥1 SDOH Z-code in a given year (right y-axis), overall (red) and stratified by provider site type (NHS-funded providers in green; independent providers in navy). The figure illustrates temporal changes in both episode-level documentation and provider-level uptake of SDOH Z-codes.

Among the 201 of 333 providers that recorded SDOH Z-codes during the study period, documentation varied substantially (Figure 3). Providers with fewer than seven recorded instances in any given year were excluded for disclosure control.

**Figure 3:**
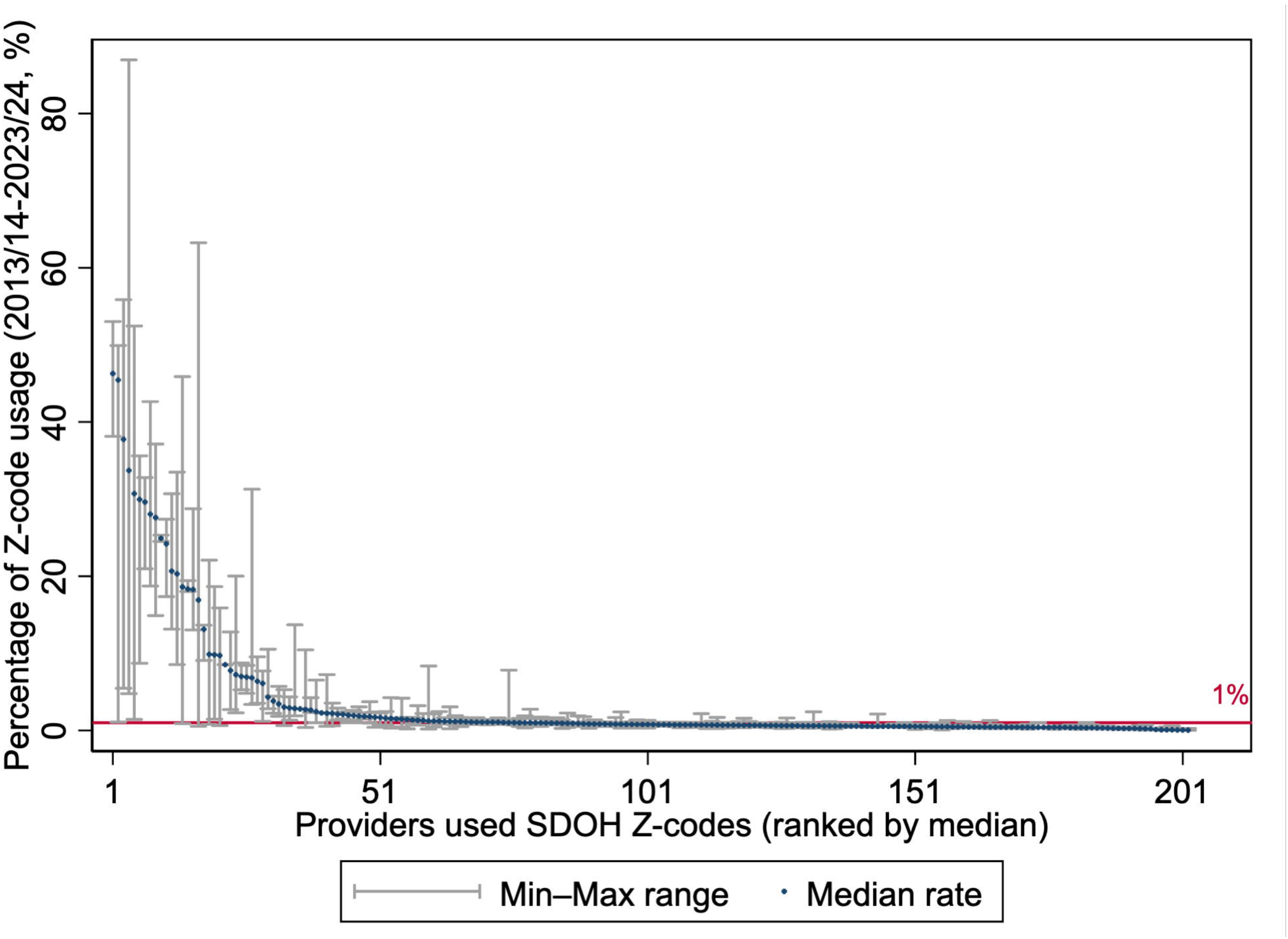
Between- and within-provider variation in SDOH Z-code recording in England, 2013/14-2023/24. Note: Each dot represents the median proportion of inpatient episodes per provider in which at least one Z-code (Z55-Z65) was recorded. Providers with 1-7 episodes with SDOH Z-codes over the study period were excluded to ensure rate stability and comply with small number suppression requirements. Grey vertical lines indicate the interquartile range (25th to 75th percentile) for each provider across the 10-year period. Providers are ranked by median Z-code rate to illustrate variation in coding practices and potential differences in documentation culture, resources, or patient populations. The horizontal dashed line indicates a 1% Z-code documentation threshold. Total n of provider over the 10 years was 333.

The median percentage of episodes with Z-codes was 46.3% in the highest-recording proviers. The interquartile ranges (25th-75th percentile) also varied considerably, with some providers showing consistently higher recording rates and others exhibiting greater year-to-year fluctuation.

### 3.2. Z-code use in 2023/24

In 2023/24, 167,341 adult inpatient episodes had at least one SDOH Z-code recorded (0.97% of all episodes, Table 1). Documentation varied by clinical context but was concentrated within a small number of domains (Figure 4). Episodes with mental health (10.7%), maternal and perinatal (12.5%), and injury and poisoning (11.1%) diagnoses had the highest SDOH documentation relative to their overall episode volume (0.8%, 7.1%, 4.9%, respectively), although a substantial proportion of Z-codes also arose from episodes classified as general physical health conditions.

**Figure 4:**
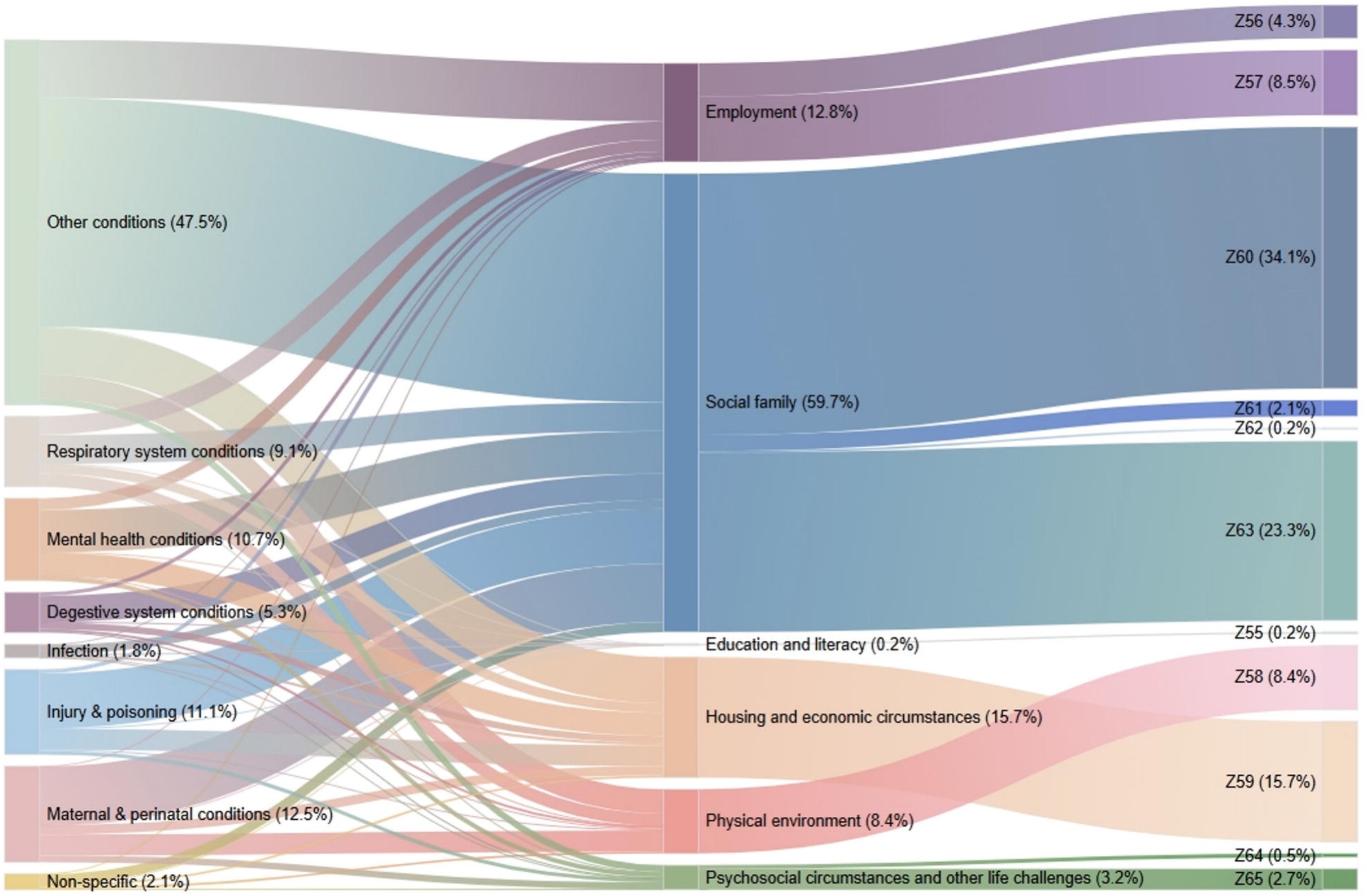
Alluvial diagram -the primary diagnosis category (ICD-10 chapter) and the first recorded SDOH Z-code per episode (n = 167,341) Note: Z55, Problems related to education and literacy; Z56, Problems related to employment and unemployment; Z57, Occupational exposure to risk-factors; Z58, Problems related to physical environment; Z59, Problems related to housing and economic circumstances; Z60, Problems related to social environment; Z61, Problems related to negative life events in childhood ; Z62, Other problems related to upbringing; Z63, Other problems related to primary support group, including family circumstances; Z64, Problems related to certain psychosocial circumstances; Z65, Problems related to other psychosocial circumstances. Other conditions: all remaining ICD-10 codes.

**Table 1:**
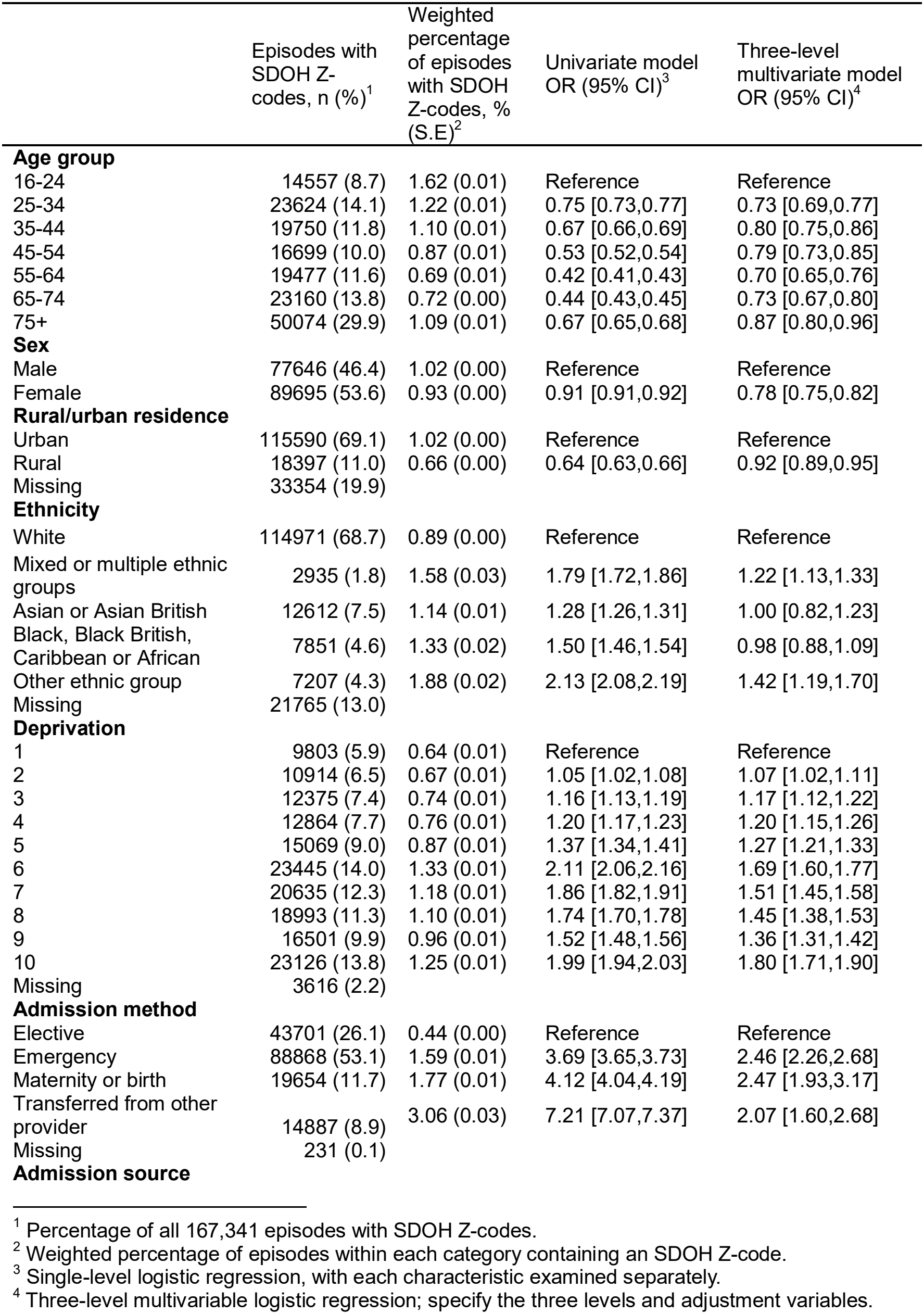
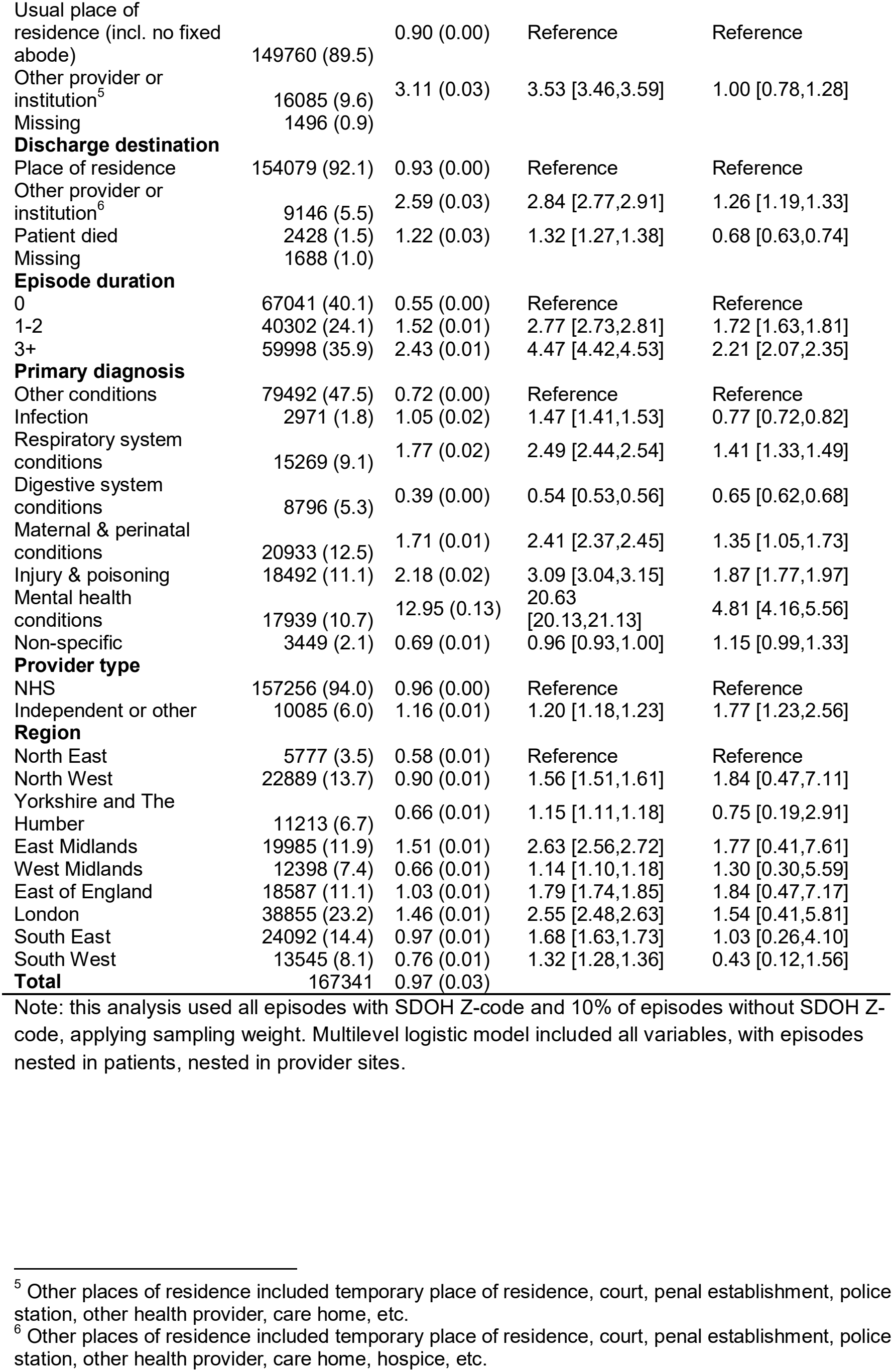
Distribution of episodes with SDOH Z-codes in 2023/24 (total episode N= 1,721,0378)

|  | Episodes with SDOH Z-codes, n (%)<sup>1</sup> | Weighted percentage of episodes with SDOH Z-codes, % (S.E)<sup>2</sup> | Univariate model OR (95% CI)<sup>3</sup> | Three-level multivariate model OR (95% CI)<sup>4</sup> |
|---|---|---|---|---|
| **Age group** |  |  |  |  |
| 16-24 | 14557 (8.7) | 1.62 (0.01) | Reference | Reference |
| 25-34 | 23624 (14.1) | 1.22 (0.01) | 0.75 [0.73,0.77] | 0.73 [0.69,0.77] |
| 35-44 | 19750 (11.8) | 1.10 (0.01) | 0.67 [0.66,0.69] | 0.80 [0.75,0.86] |
| 45-54 | 16699 (10.0) | 0.87 (0.01) | 0.53 [0.52,0.54] | 0.79 [0.73,0.85] |
| 55-64 | 19477 (11.6) | 0.69 (0.01) | 0.42 [0.41,0.43] | 0.70 [0.65,0.76] |
| 65-74 | 23160 (13.8) | 0.72 (0.00) | 0.44 [0.43,0.45] | 0.73 [0.67,0.80] |
| 75+ | 50074 (29.9) | 1.09 (0.01) | 0.67 [0.65,0.68] | 0.87 [0.80,0.96] |
| **Sex** |  |  |  |  |
| Male | 77646 (46.4) | 1.02 (0.00) | Reference | Reference |
| Female | 89695 (53.6) | 0.93 (0.00) | 0.91 [0.91,0.92] | 0.78 [0.75,0.82] |
| **Rural/urban residence** |  |  |  |  |
| Urban | 115590 (69.1) | 1.02 (0.00) | Reference | Reference |
| Rural | 18397 (11.0) | 0.66 (0.00) | 0.64 [0.63,0.66] | 0.92 [0.89,0.95] |
| Missing | 33354 (19.9) |  |  |  |
| **Ethnicity** |  |  |  |  |
| White | 114971 (68.7) | 0.89 (0.00) | Reference | Reference |
| Mixed or multiple ethnic groups | 2935 (1.8) | 1.58 (0.03) | 1.79 [1.72,1.86] | 1.22 [1.13,1.33] |
| Asian or Asian British | 12612 (7.5) | 1.14 (0.01) | 1.28 [1.26,1.31] | 1.00 [0.82,1.23] |
| Black, Black British, Caribbean or African | 7851 (4.6) | 1.33 (0.02) | 1.50 [1.46,1.54] | 0.98 [0.88,1.09] |
| Other ethnic group | 7207 (4.3) | 1.88 (0.02) | 2.13 [2.08,2.19] | 1.42 [1.19,1.70] |
| Missing | 21765 (13.0) |  |  |  |
| **Deprivation** |  |  |  |  |
| 1 | 9803 (5.9) | 0.64 (0.01) | Reference | Reference |
| 2 | 10914 (6.5) | 0.67 (0.01) | 1.05 [1.02,1.08] | 1.07 [1.02,1.11] |
| 3 | 12375 (7.4) | 0.74 (0.01) | 1.16 [1.13,1.19] | 1.17 [1.12,1.22] |
| 4 | 12864 (7.7) | 0.76 (0.01) | 1.20 [1.17,1.23] | 1.20 [1.15,1.26] |
| 5 | 15069 (9.0) | 0.87 (0.01) | 1.37 [1.34,1.41] | 1.27 [1.21,1.33] |
| 6 | 23445 (14.0) | 1.33 (0.01) | 2.11 [2.06,2.16] | 1.69 [1.60,1.77] |
| 7 | 20635 (12.3) | 1.18 (0.01) | 1.86 [1.82,1.91] | 1.51 [1.45,1.58] |
| 8 | 18993 (11.3) | 1.10 (0.01) | 1.74 [1.70,1.78] | 1.45 [1.38,1.53] |
| 9 | 16501 (9.9) | 0.96 (0.01) | 1.52 [1.48,1.56] | 1.36 [1.31,1.42] |
| 10 | 23126 (13.8) | 1.25 (0.01) | 1.99 [1.94,2.03] | 1.80 [1.71,1.90] |
| Missing | 3616 (2.2) |  |  |  |
| **Admission method** |  |  |  |  |
| Elective | 43701 (26.1) | 0.44 (0.00) | Reference | Reference |
| Emergency | 88868 (53.1) | 1.59 (0.01) | 3.69 [3.65,3.73] | 2.46 [2.26,2.68] |
| Maternity or birth | 19654 (11.7) | 1.77 (0.01) | 4.12 [4.04,4.19] | 2.47 [1.93,3.17] |
| Transferred from other provider | 14887 (8.9) | 3.06 (0.03) | 7.21 [7.07,7.37] | 2.07 [1.60,2.68] |
| Missing | 231 (0.1) |  |  |  |
| **Admission source** |  |  |  |  |
| Usual place of residence (incl. no fixed abode) | 149760 (89.5) | 0.90 (0.00) | Reference | Reference |
| Other provider or institution<sup>5</sup> | 16085 (9.6) | 3.11 (0.03) | 3.53 [3.46,3.59] | 1.00 [0.78,1.28] |
| Missing | 1496 (0.9) |  |  |  |
| **Discharge destination** |  |  |  |  |
| Place of residence | 154079 (92.1) | 0.93 (0.00) | Reference | Reference |
| Other provider or institution<sup>6</sup> | 9146 (5.5) | 2.59 (0.03) | 2.84 [2.77,2.91] | 1.26 [1.19,1.33] |
| Patient died | 2428 (1.5) | 1.22 (0.03) | 1.32 [1.27,1.38] | 0.68 [0.63,0.74] |
| Missing | 1688 (1.0) |  |  |  |
| **Episode duration** |  |  |  |  |
| 0 | 67041 (40.1) | 0.55 (0.00) | Reference | Reference |
| 1-2 | 40302 (24.1) | 1.52 (0.01) | 2.77 [2.73,2.81] | 1.72 [1.63,1.81] |
| 3+ | 59998 (35.9) | 2.43 (0.01) | 4.47 [4.42,4.53] | 2.21 [2.07,2.35] |
| **Primary diagnosis** |  |  |  |  |
| Other conditions | 79492 (47.5) | 0.72 (0.00) | Reference | Reference |
| Infection | 2971 (1.8) | 1.05 (0.02) | 1.47 [1.41,1.53] | 0.77 [0.72,0.82] |
| Respiratory system conditions | 15269 (9.1) | 1.77 (0.02) | 2.49 [2.44,2.54] | 1.41 [1.33,1.49] |
| Digestive system conditions | 8796 (5.3) | 0.39 (0.00) | 0.54 [0.53,0.56] | 0.65 [0.62,0.68] |
| Maternal & perinatal conditions | 20933 (12.5) | 1.71 (0.01) | 2.41 [2.37,2.45] | 1.35 [1.05,1.73] |
| Injury & poisoning | 18492 (11.1) | 2.18 (0.02) | 3.09 [3.04,3.15] | 1.87 [1.77,1.97] |
| Mental health conditions | 17939 (10.7) | 12.95 (0.13) | 20.63 [20.13,21.13] | 4.81 [4.16,5.56] |
| Non-specific | 3449 (2.1) | 0.69 (0.01) | 0.96 [0.93,1.00] | 1.15 [0.99,1.33] |
| **Provider type** |  |  |  |  |
| NHS | 157256 (94.0) | 0.96 (0.00) | Reference | Reference |
| Independent or other | 10085 (6.0) | 1.16 (0.01) | 1.20 [1.18,1.23] | 1.77 [1.23,2.56] |
| **Region** |  |  |  |  |
| North East | 5777 (3.5) | 0.58 (0.01) | Reference | Reference |
| North West | 22889 (13.7) | 0.90 (0.01) | 1.56 [1.51,1.61] | 1.84 [0.47,7.11] |
| Yorkshire and The Humber | 11213 (6.7) | 0.66 (0.01) | 1.15 [1.11,1.18] | 0.75 [0.19,2.91] |
| East Midlands | 19985 (11.9) | 1.51 (0.01) | 2.63 [2.56,2.72] | 1.77 [0.41,7.61] |
| West Midlands | 12398 (7.4) | 0.66 (0.01) | 1.14 [1.10,1.18] | 1.30 [0.30,5.59] |
| East of England | 18587 (11.1) | 1.03 (0.01) | 1.79 [1.74,1.85] | 1.84 [0.47,7.17] |
| London | 38855 (23.2) | 1.46 (0.01) | 2.55 [2.48,2.63] | 1.54 [0.41,5.81] |
| South East | 24092 (14.4) | 0.97 (0.01) | 1.68 [1.63,1.73] | 1.03 [0.26,4.10] |
| South West | 13545 (8.1) | 0.76 (0.01) | 1.32 [1.28,1.36] | 0.43 [0.12,1.56] |
| **Total** | 167341 | 0.97 (0.03) |  |  |

<sup>1</sup> Percentage of all 167,341 episodes with SDOH Z-codes.
<sup>2</sup> Weighted percentage of episodes within each category containing an SDOH Z-code.
<sup>3</sup> Single-level logistic regression, with each characteristic examined separately.
<sup>4</sup> Three-level multivariable logistic regression; specify the three levels and adjustment variables.
Note: this analysis used all episodes with SDOH Z-code and 10% of episodes without SDOH Z-code, applying sampling weight. Multilevel logistic model included all variables, with episodes nested in patients, nested in provider sites.
<sup>5</sup> Other places of residence included temporary place of residence, court, penal establishment, police station, other health provider, care home, etc.
<sup>6</sup> Other places of residence included temporary place of residence, court, penal establishment, police station, other health provider, care home, hospice, etc.

Across all diagnostic categories, the most commonly recorded first recorded SDOH domain was social and family circumstances (Z60-Z63), accounting for 60% of Z-coded episodes. This was followed by housing and economic circumstances (Z59) and employment-related problems (Z56-Z57). The predominance of Z60-Z63 codes was consistent across diagnostic groups, suggesting broad use of these codes rather than diagnosis-specific targeting. Z59 codes were more frequently recorded among episodes related to mental health and injury or poisoning, while physical environment (Z58) was more common in maternal and perinatal episodes. In contrast, education and literacy (Z55) was rarely documented.

Notably, 92.8% of episodes with any SDOH Z-code contained only a single Z-code (Table S2), indicating limited recording of multiple social needs within the same hospital episode. The predominance of Z60-Z63 and Z59 codes was also observed when Z-codes recorded in any diagnosis position were analysed (Table S3).

Regional Z-code documentation rates varied across England, with the highest episode-level rates in the East Midlands and London (1.54% and 1.46%, respectively). The North East had the highest proportions of providers recording any Z-code, but among the lowest episode-level rates (Figure S2).

### 3.3. Factors associated with Z-code use (2023/24)

Z-code documentation varied significantly across demographic, clinical, and provider characteristics (Table 1). Higher prevalence was observed among younger adults (16-24 years) and those aged 75 years and over, males, patients from ethnic minority groups, and urban residents. Z-codes were more frequently recorded in emergency, maternity, and inter-provider transfer admissions, other admission and discharge source, and increased with longer length of stay.

Marked variation was seen by primary diagnosis, with the highest prevalence among episodes with mental and behavioural disorders (12.95%), followed by injury and poisoning (2.18%), respiratory conditions (1.77%), and maternal and perinatal conditions (1.71%). Z-code use was slightly higher in independent providers than in NHS providers. Z-code recording varied across IMD deciles, with the highest prevalence in decile 6 (14.0%), followed closely by decile 10 (13.8%).

Compared with patients aged 16-24 years, older age groups had lower odds of having a Z-code recorded, and patients who were female and from rural area were less likely to have a Z-code documented than their counterparts (OR=0.78, 95% CI=0.75-0.82, OR=0.92, 95% CI=0.89-0.95, respectively). Higher odds were observed among patients from mixed or multiple ethnic groups (OR=1.22, 95% CI=1.13-1.33) and other ethnic groups (OR=1.42, 95% CI=1.19-1.70), and among those living in more deprived areas, with the highest odds in the most deprived decile (OR=1.80, 95% CI=1.71-1.90). Z-codes were more frequently recorded in emergency (OR=2.46, 95% CI=2.26-2.68), maternity admissions (OR=2.47, 95% CI=1.93-3.17), transfers between healthcare provider organisations (OR=2.07, 95%CI=1.60-2.68), and in episodes with three days or more hospital stays (OR=2.21, 95 %CI=2.07-2.35). Mental health diagnoses showed the strongest association with Z-code documentation (OR=4.81, 95% CI=4.16-5.56), followed by injury and poisoning (OR=1.87, 95% CI=1.77-1.97). Episodes treated in independent providers also had higher odds of Z-code recording (OR=1.77, 95% CI=1.25-2.56). Provider-level variation was substantial (variance = 5.09, Standard Error [SE] = 1.13; Intraclass Correlation Coefficient [ICC] = 0.50), while patient-level variation was smaller (variance = 1.71, SE = 0.59; ICC = 0.17).

### 3.4. Agreement of Z-codes with proxy SDOH indicators (2023/24)

Concordance between SDOH Z-codes and external or proxy indicators was generally modest (Table 2). Across IMD deciles, the prevalence of any Z-code increased with area-level deprivation, with a small absolute gradient (Slope Index of Inequality [SII] = 0.003, 95% CI=0.003-0.003) but a moderate relative gradient (Relative Index of Inequality [RII] = 1.42, 95% =CI 1.41-1.43), indicating higher relative use of Z-codes in more deprived areas despite limited absolute differences. For education, employment, and economic Z-codes (Z55-Z59), agreement with area-level deprivation was minimal (κ=0.002, correlation=0.067). Psychosocial Z-codes (Z64-Z65) were more strongly associated with mental health diagnoses (B=3.62, 95% CI=3.56-3.68) but agreement remained low (κ=0.019). These findings suggest that Z-codes capture only a subset of social needs, and that area-level deprivation and individual-level Z-code recording measure different constructs at different levels.

**Table 2:** Concordance with external and proxy SDOH measures.

| **Z-code Domain** | **Indicator** | **Standardised % Difference** | **Correlation coefficient (B, 95% CI)** | **Kappa** | **SII (95% CI)** | **RII (95% CI)** |
|---|---|---|---|---|---|---|
| **Any Z-code (Z55-Z65)** | IMD decile (area-level deprivation) |  |  |  | 0.003 (0.003, 0.003) | 1.42 (1.41, 1.43) |
| **Z55-Z59** (Education, employment, economic) | Deprivation (IMD 0-5 v.s. 6-10) | 3.9 | 0.067 (0.65-0.68) | 0.002 |  |  |
| **Z64-Z65** (Psychosocial or behavioural) | Mental/behavioural disorders (yes v.s. no) | 14.0 | 3.62 (3.56, 3.68) | 0.019 |  |  |

## 4. Discussion

This national study shows that ICD-10 SDOH Z-codes remain infrequently and inconsistently used in English hospital inpatient data despite increasing policy attention to social determinants (Buzelli et al., 2022). Over a decade, Z-code use increased only modestly (from 0.70% to 0.97%), was concentrated in a narrow set of domains, predominantly social and family circumstances, and varied across providers. Documentation was most common in mental health, maternity, and injury-related care, and most episodes (92.8%) contained only a single code. Concordance with area-level deprivation and proxy indicators was weak. These findings indicate that current Z-code documentation is low and unlikely to reflect systematic recording of patients’ social circumstances, limiting its value for equity monitoring and health system planning.

### 4.1. Comparison with previous literature

Z-code use in England was substantially lower than in France, where recording rose from 5.1% to 9.4% between 2012 and 2022, and also the United States, where the median was 1.4% prior to 2024 (Baker et al., 2025, Fernandes et al., 2025). These differences may largely reflect structural factors. In France, clearer national coding guidelines have supported uptake (Fernandes et al., 2025). In the US, certain Medicare reimburses SDOH risk assessments, and homelessness-related Z-codes have been reclassified as reimbursable comorbidities (Centers for Medicare & Medicaid Services, 2023, Nepal et al., 2025). England appears to lack comparable incentives: SDOH Z-codes are non-mandatory, not linked to payment or quality frameworks, and have no associated national guidance. Although UK researchers and policy organisations have advocated routine collection of patients’ social needs in healthcare settings, this has not translated into universal requirements for SDOH Z-code recording (Moscrop et al., 2020, Buzelli et al., 2022).

The most commonly recorded domain in England was social and family circumstances (Z60-Z63), consistent with French findings but contrasting with the US, where housing and economic codes (Z59) predominate (Baker et al., 2025, Fernandes et al., 2025). These differences may reflect variation in documentation practices, coding standards and financial incentives, rather than underlying social needs alone. As most Z-coded episodes (92.8%) contained only one code, the distribution of recorded domains may not capture the full range of patients’ social circumstances. In publicly funded healthcare systems, social circumstances may be documented during discharge planning and care coordination, potentially making relational issues more visible. In the US, recent reimbursement reforms have introduced financial incentives for recording certain housing-related Z-codes, potentially influencing which social circumstances are captured in administrative data (Centers for Medicare & Medicaid Services, 2023, Nepal et al., 2025).

NHS-funded providers consistently recorded Z-codes at higher rates than independent providers (92.2% vs 44.7% recording at least one code in 2023/24), mirroring French findings where over 90% of public hospitals but only around 50% of private non-profit hospitals recorded SDOH codes annually (Fernandes et al., 2025). However, providers with larger episode volumes are more likely to record at least one Z-code even when their underlying rates are low, so this binary measure describes the spread of recording rather than coding intensity or organisational commitment, and the NHS-independent difference may partly reflect provider size. Among the 278 English providers that ever recorded a Z-code, documentation rates varied widely, suggesting differences in local coding practices, service configuration, and organisational awareness. Independent providers showed a temporary increase in episode-level Z-code recording in 2021/22–2022/23, without a corresponding increase in the proportion of providers recording any Z-codes. This may reflect changes in coding intensity or patient case mix within particular providers rather than widespread adoption, although the underlying reasons remain unclear.

Although independent providers had lower overall Z-code rates, they showed higher adjusted odds of recording. This reversal may reflect case-mix confounding: independent providers treat more elective, lower-complexity patients, but after adjusting for admission type, diagnosis, and length of stay, their episodes were more likely to include a Z-code. This may indicate specific documentation practices in some independent providers, though further investigation is needed.

Consistent with previous studies, higher recording rates were observed in episodes involving mental and behavioural disorders, and injury and poisoning episodes (Truong et al., 2020, Bensken et al., 2022, Hendricks-Sturrup et al., 2024). Our study also identified higher recording rates in maternal and perinatal-related episodes. These settings more routinely assess psychosocial risk and safeguarding concerns, supported by multidisciplinary teams and established referral pathways to social services (Enich and Tiderington, 2025, Kepper et al., 2023). In mental health and injury-related care, social and family circumstances may be more frequently documented as contributing to the presenting condition, supporting their assignment under national clinical coding standards (NHS England, 2026). In maternity care, dedicated electronic record systems with structured risk-assessment fields may facilitate the documentation and subsequent coding of social circumstances. By contrast, in other medical and surgical settings, social needs may be recognised but less systematically assessed or coded, documented only in free text, or not meet the criteria for Z-code assignment (Hong et al., 2022, Bazoge et al., 2025). These differences may help explain why Z-code recording is widespread at the provider level but remains uncommon at the episode level, potentially reflecting concentration within particular clinical settings (Truong et al., 2020). Higher recording rates associated with longer hospital stays and emergency, maternity, and inter-provider transfer admissions may also reflect differences in clinical complexity, documentation opportunities and care coordination needs (Enich and Tiderington, 2025, Kepper et al., 2023, Fernandes et al., 2025).

Higher Z-code recording among younger adults in England, consistent with previous studies (Baker et al., 2025), might reflect their greater representation in mental health and emergency settings rather than higher underlying social need. Lower odds among female and rural residence align with prior work (Truong et al., 2020, Guo et al., 2020, Baker et al., 2025). However, international evidence on demographic patterns is mixed, with some studies reporting higher use among older adults or women (Fernandes et al., 2025, Truong et al., 2020, Guo et al., 2020). Patients from mixed and other ethnic minority groups had higher adjusted odds of Z-code recording than White patients in England. This differs from US studies, which have more frequently reported higher recording among Black patients (Truong et al., 2020, Kepper et al., 2023). Cross-setting comparisons should be made cautiously given differences in population characteristics, socioeconomic circumstances, healthcare systems, and coding practices. Residual socioeconomic confounding and differential documentation practices may also contribute to the observed patterns.

Although Z-code prevalence increased with area-level deprivation, the absolute gradient was small, while relative differences were moderate. Higher recording in more deprived areas may reflect greater visibility of social needs in clinical encounters rather than systematic identification of disadvantage. Concordance analyses on area-level deprivation and economic-related Z-codes (Z55-Z59) showed weak associations and minimal agreement, while mental health diagnoses were more strongly associated with psychosocial Z-codes (Z64-Z65), though remain low. These results should be interpreted cautiously: area-level deprivation is an ecological measure, while Z-codes are individual-level indicators, and low agreement partly reflects this level mismatch rather than poor Z-code validity alone. Overall, Z-codes appear to capture only a subset of clinically relevant social needs, most reliably when those needs directly influence clinical management.

### 4.2. Strengths and limitations

This study provides the first national assessment of SDOH Z-code use in English hospital data, drawing on near-complete coverage of NHS-funded inpatient activity through HES. The combination of trend analysis, multilevel modelling, and concordance assessment provides a comprehensive picture of current documentation practice.

Several limitations should be acknowledged. First, Z-code absence does not mean social needs were not identified; they may be recorded in free-text notes, discharge summaries, or external systems not captured in HES. This study therefore assesses coding practice rather than true prevalence of social need. Second, HES includes only NHS-funded care, and provider-level analyses may obscure within-trust variation across clinical sites or specialties. Third, we were also unable to assess clinician-level factors, local coding guidance, or organisational policies that may influence Z-code use. Fourth, the 2023/24 analyses included all episodes with SDOH Z-codes and a 10% random sample of episodes without these codes. Although probability weights were applied to account for the sampling design, estimates may have been less precise than those derived from the full dataset, particularly for small subgroups. Finally, the concordance analysis compares ecological and individual-level measures, and low kappa values should be interpreted with this limitation in mind.

### 4.3. Implications for policy, practice, and research

The low and uneven use of Z-codes means they cannot currently support reliable equity monitoring or service planning in England. Improving this requires action at multiple levels.

At policy level, attaching Z-code documentation to existing incentive frameworks, such as the Commissioning for Quality and Innovation (CQUIN) programme or Care Quality Commission (CQC) quality ratings, would give providers a concrete reason to invest in SDOH coding. International experience suggests that stronger policy levers can substantially increase uptake (Centers for Medicare & Medicaid Services, 2023, Nepal et al., 2025, Fernandes et al., 2025, U.S. Department of Health and Human Services, 2023). Integrated Care Systems (ICSs), now responsible for population health management across health and social care boundaries, are well placed to coordinate Z-code adoption across providers and reduce the marked provider-level variation observed in this study. Complementing improved coding, linking hospital records with local authority housing, benefits, and education data could provide richer SDOH profiles while reducing the burden on clinicians. The forthcoming transition to ICD-11 also offers an opportunity to embed social data collection into the new classification framework from the outset.

Structured recording of social needs could help health systems identify documented needs across patient groups, target support and evaluate service responses. Within routinely collected hospital data, SDOH Z-codes provide a standardised means of linking recorded social circumstances to clinical encounters, diagnoses and outcomes at scale. However, their value depends on the completeness and consistency of recording: the absence of a code should not be interpreted as the absence of social need.

In practice, clarity is needed on who records social needs and when. Clinical coders assign ICD-10 codes using information documented in patients’ medical records and discharge summaries (Terminology and Classifications Delivery Service, 2023); undocumented social needs therefore cannot be coded. Variation in Z-code recording may reflect differences in clinical documentation across trusts and in coding practices between individual coders and organisations, although our study could not distinguish these mechanisms. Interventions should therefore address both documentation during clinical encounters and the subsequent coding process (Kepper et al., 2023, Enich and Tiderington, 2025, Moscrop et al., 2020).

Opportunities to collect social information may also be limited in time-pressured settings such as emergency departments. Relevant information may be held in primary care records but not consistently accessible, updated or transferred across care settings. Documentation may be more systematic when social circumstances trigger specific statutory responsibilities, such as referrals for patients experiencing or at risk of homelessness (Department of Health & Social Care, 2018). These challenges highlight the importance of interoperable, longitudinal records that allow social information to be updated as circumstances change and accessed across healthcare settings.

In the US, some electronic health record templates incorporating Protocol for Responding to and Assessing Patients’ Assets, Risks and Experiences (PRAPARE) can map social-needs screening responses to ICD-10-CM Z-codes (American Hospital Association, 2022). A similar approach could support structured documentation and coding in England and other countries, but would require adaptation to national coding standards and evaluation across clinical settings, considering patient acuity, staff capacity and available referral pathways. Higher recording rates among episodes with mental health diagnoses warrant further investigation to identify potentially transferable practices, while accounting for differences in patient needs and care processes.

The feasibility and value of extending structured social-needs screening into general medical and surgical care should be evaluated alongside pathways for responding to identified needs. Natural language processing may also help identify documented SDOH in free text, although these approaches require careful validation and cannot recover needs that were never documented (Bazoge et al., 2025, Patra et al., 2021). Future qualitative research involving clinicians, social workers, patients and clinical coders could explore barriers and facilitators to identifying, documenting and coding social needs in secondary care.

## 5. Conclusion

SDOH Z-code recording in English hospital inpatient care remained limited and uneven, with substantial variation between providers, clinical settings and patient groups. As the absence of a code does not indicate the absence of social need, current recording captures only a selective picture of patients’ social circumstances, limiting its usefulness for monitoring health inequalities and informing service planning. Improving its utility is likely to require more consistent clinical documentation, clearer national guidance on coding, and evaluation of approaches to recording social needs across care settings.

## Ethics declaration

Ethical approval was obtained from the University of Bristol’s Research Ethics Committee (Ref: 28027). Individual participant consent was not required.

## Availability of data and materials

Hospital Episode Statistics, copyright © 2026, re-used with the permission of NHS England Digital. All rights reserved. The authors do not have permission to share data.

## Declaration of generative AI and AI-assisted technologies in the manuscript preparation process

During the preparation of this work, the authors used ChatGPT to assist with grammar and language editing only. All content, such as data interpretation and scientific argumentation, was independently developed by the authors. After using this tool, the authors reviewed and edited the content as needed and takes full responsibility for the content of the published article.

