## Appendix for "Use of ICD-10 Z-Codes for Social Determinants of Health in English Hospital Inpatient Data"

**Supplementary materials**

Table S1: Definition of variables

| **Variable** | **Definition** | **Derivation** |
| --- | --- | --- |
| Age categorical | Age groups: 16-24, 25-34, 35-44, 45-54, 55-64, 65-74, 75 + | The patient's age at the start of the episode. This field is derived in HES APC from the episode start date (EPISTART) and the patient's date of birth (DOB). |
| Sex | Male, Female | Recorded in HES APC, excluding “not specific” and “not known”. |
| Rural/urban residence | Rural or urban | Provided by HES APC - A code that describes the nature of an Output Area in terms of its morphology (hamlet, town, urban, etc) and context (sparse or less sparse), derived in HES from the patient's postcode (HOMEADD). |
| Ethnicity | 5 categories, as defined in the Census: White; Mixed or multiple ethnic groups; Asian or Asian British; Black, African, Caribbean or Black British; Other. | Derived from information in the HES APC at index date, or if missing at index date, derived from prior to index date.  (https://academic.oup.com/jpubhealth/article/36/4/684/1529704) |
| Patient area-based deprivation | 10 categories: 1 least deprived -10 most deprived | Index decile used as proxy for socioeconomic status. Provided by HES APC - The IMD Overall Ranking to identify which one of ten groups a Lower Super Output Area belongs to, from most deprived through to least deprived. |
| Region | 9 categories | Provided by HES APC - The Government Office Region (GOR) of treatment, derived from the provider code (PROCODE). It indicates the GOR area within which the treatment took place. |
| Admission method | 4 categories: elective, emergency, maternity or birth, transferred from other provider | A code to identify how the patient was admitted to hospital. Derived from admission method (ADMIMETH) in the HES APC: Elective (11-13), emergency (21-28), maternity (31, 32, 82, 83), inter-transfer (81), missing (98, 99) |
| Admission source | 2 categories: Usual place of residence (incl. no fixed abode), other provider or institution | A code to identify where the patient was immediately prior to admission. Derived from admission source (ADMISORC) in the HES APC: Usual place of residence (incl. no fixed abode), other (29-86) |
| Discharge destination | 3 categories: Usual place of residence (incl. no fixed abode), patient died, other | A code to identify where the patient was due to go on leaving hospital. Derived from discharge destination (DISDEST) in the HES APC: Usual place of residence (incl. no fixed abode), other (29-88, except 79), patient died or still birth (79) |
| Episode duration | 3 categories: 0, 1-2, 3+ days | Derived from episode duration (EPIDUR) in the HES APC. |
| Provider type | 2 categories: NHS, independent or other provider | Derived from provider type (PROTYPE) in the HES APC: NHS (care trust, CCG, NHS foundation trust, primary care trust, NHS trust), independent or other provider (independent sector provider and other provider organisation) |
| Primary diagnoses category | 8 categories: (Infection, Respiratory, Digestive, Pregnancy/Childbirth-related, Injury/Poisoning), Mental Health, Non-specific (Chapter XVIII and XXI), and Other | Derived from primary diagnoses in the HES APC: Certain infectious and parasitic diseases  (A00-B99), Chapter X Diseases of the respiratory system (J00-J99), Diseases of the digestive system (K00-K93), Mental and behavioural disorders (F00-F99), Pregnancy, childbirth and the puerperium (O00-O99), Injury, poisoning and certain other consequences of external causes (S00-T98), Non-specific (Q00-Q99, Z00-Z99), alongside a broad reference category of other conditions (all remaining ICD-10 chapters). |

Table S2 Distribution of number of SDOH codes per episode in 2023/24

| **Episodes with/without SDOH Z-codes** | **Freq.** | **Percent (%)** |
| --- | --- | --- |
| Episodes without SDOH Z-codes | 17,043,037 | 99.03 |
| Episodes with SDOH Z-codes | 167,341 | 0.79 |
| Total episodes | 17,210,378 |  |
| **Number of SODH Z-codes** | **Freq.** | **Percent (%)** |
| 1 | 155,310 | 92.81 |
| 2 | 9,739 | 5.82 |
| 3 | 1,680 | 1.00 |
| 4 | 456 | 0.27 |
| 5 | 115 | 0.07 |
| 6 | 31 | 0.02 |
| 7 | 8 | <0.01 |
| 8 | 2 | <0.01 |
| Total | 167,341 |  |

Table S3: Distribution of all SDOH Z-codes documented in any diagnosis position by domain in 2023/24 (capturing the full range of social factors documented during the episode)

| **Domain** | **ICD-10** | **Description** | **N and % among episodes with SDOH Z-codes** |
| --- | --- | --- | --- |
| Education and literacy | Z55 | Problems related to education and literacy | 419 (0.2) |
| Employment | Z56 | Problems related to employment and unemployment | 8116 (4.5) |
|  | Z57 | Occupational exposure to risk-factors | 14448 (7.9) |
| Physical environment | Z58 | Problems related to physical environment | 14309 (7.8) |
| Housing and economic circumstances | Z59 | Problems related to housing and economic circumstances | 29214 (16.0) |
| Social family | Z60 | Problems related to social environment | 59483 (32.6) |
|  | Z61 | Problems related to negative life events in childhood | 5569 (3.1) |
|  | Z62 | Other problems related to upbringing | 675 (0.4) |
|  | Z63 | Other problems related to primary support group, including family circumstances | 43849 (24.0) |
| Psychosocial circumstances and other life challenges | Z64 | Problems related to certain psychosocial circumstances | 806 (0.4) |
|  | Z65 | Problems related to other psychosocial circumstances | 5597 (3.1) |

Figure S1

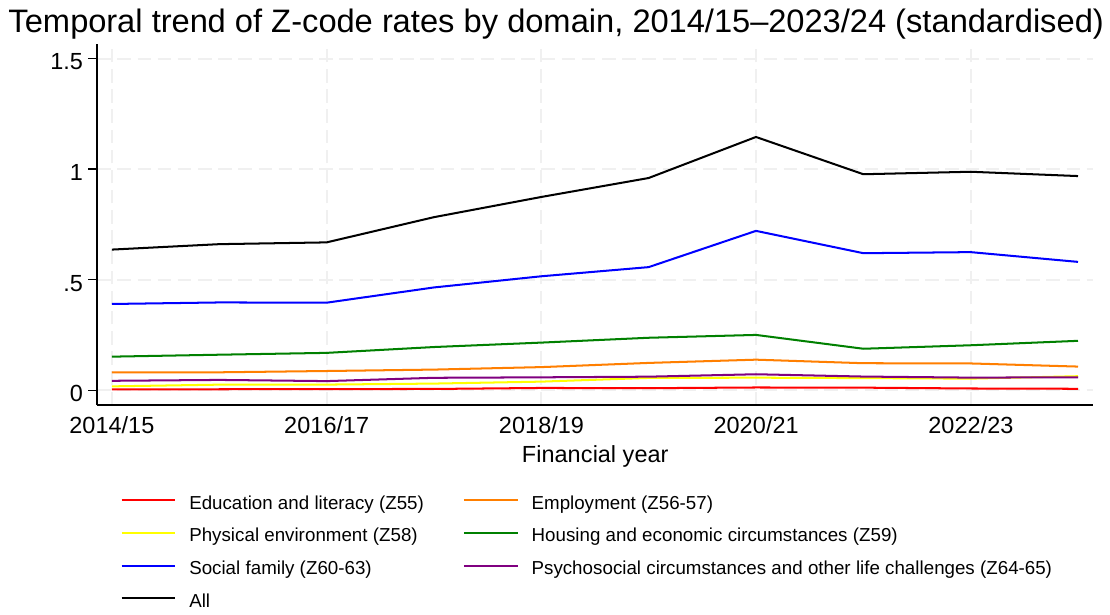

Figure S2

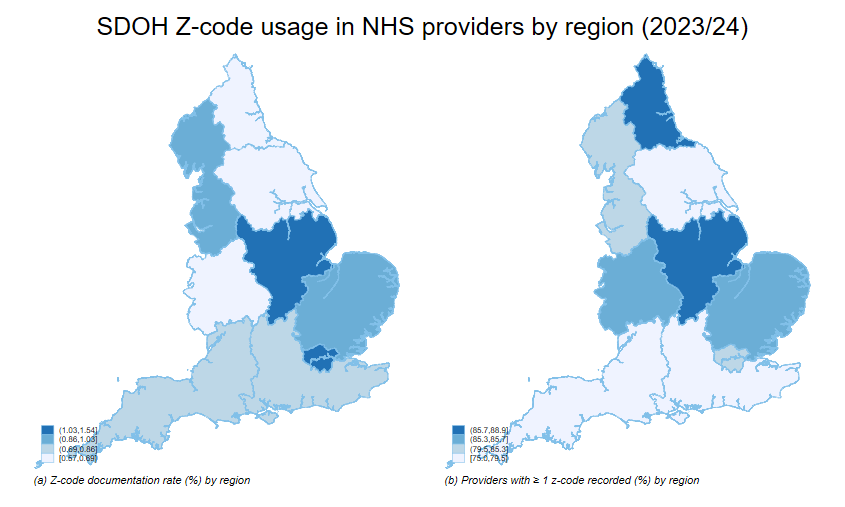
